# Predicting progression in smoldering multiple myeloma: a dynamic AI model that updates risk at every clinical visit

**DOI:** 10.64898/2026.12.13.26370313

**Authors:** Anish K. Simhal, Ross S. Firestone, Cecilie Velsoe Maeng, Mikkel Werling, Theresia Akhlaghi, Kevin Miller, Juan-Jose Garces, Kylee H. Maclachlan, Sham Mailankody, Hani Hassoun, Urvi A. Shah, Neha Korde, Carlyn R. Tan, Sridevi Rajeeve, Hamza Hashmi, Alexander M. Lesokhin, Carsten Utoft Niemann, Francesco Maura, Saad Z. Usmani, Sigrún Thorsteinsdóttir, Joseph O. Deasy, Malin Hultcrantz

## Abstract

Current methods to identify smoldering multiple myeloma (SMM) patients at high risk of progression to multiple myeloma, including the Mayo 20/2/20 model, rely on estimates of tumor burden assessed at a single time point. Newer models like PANGEA 2.0 incorporate measurements at predefined time points. Neither exploits the dense, longitudinal data generated during SMM surveillance. Using 408 SMM patients from Memorial Sloan Kettering Cancer Center and 1,044 from the Danish Lymphoid Cancer Resource (DALY-CARE), we developed and externally validated CALM (Cancer AI Longitudinal Modeling), an AI model that updates each patient’s progression risk every three months as new laboratory values arrive. CALM had a global C-index of 0.828 in the development cohort. In DALY-CARE, its global C-index was 0.803 when applied unchanged and 0.823 after fine-tuning on local data. CALM is delivered alongside an interactive dashboard showing which laboratory values drive each risk assessment and could support risk-adapted surveillance using data collected in routine clinical practice.

## Introduction

Smoldering multiple myeloma (SMM) is an asymptomatic precursor condition for multiple myeloma (MM), characterized by the presence of clonal plasma cells and the absence of myeloma-defining events, including plasma cell disorder-associated end-organ damage^1^. Compared with monoclonal gammopathy of undetermined significance (MGUS), SMM involves a higher clonal plasma cell burden and a higher risk of progression to MM. In contemporary SMM cohorts, the five-year risk of progression to MM is 30-35%^2–5^.

There is a lack of consensus regarding clinical management of SMM. While close monitoring for progression to active MM is widely recommended, often with serial monoclonal protein measurements taken every three months, some studies have suggested that early intervention with systemic therapy prior to the development of MM-associated end-organ damage carries clinical benefit for patients with high-risk (HR) SMM^6,7^. However, these studies are difficult to interpret collectively due to variable criteria for defining HR SMM^7,8^. Identifying which SMM patients are at the highest risk of imminent progression to MM, whether that be at the time of SMM diagnosis or following serial laboratory assessments, has critical clinical consequences. HR SMM patients at risk of impending end-organ damage may be poised to benefit most from early intervention, while low-risk patients may not only be spared intervention entirely but also be safely monitored with fewer clinic visits.

Commonly used risk stratification tools, including the Mayo 20/2/20 model^3^, rely on bone marrow plasmacytosis, serum monoclonal protein, and free light chain (FLC) measurements made at SMM diagnosis. Other models incorporate MM cytogenetics and immune status^9–12^. While the Mayo 20/2/20 criteria are easily applied in clinical practice, including in community practice settings where utilization of more novel risk stratification tools is infeasible^13^, these baseline models are limited by their static nature, as only values measured at diagnosis are incorporated. Newer models, including the PANGEA 2.0 model, do include time-varying covariates through landmarked Cox regression models^14,15^; however, these models reduce the serial record to each patient’s current values and a few prespecified change thresholds.

As SMM surveillance often involves laboratory measurements at multiple time points each year over several years of follow-up, there is a mismatch between the substantial data available for SMM patients and the data used for risk stratification by models accessible to clinicians and patients. Here we present CALM (Cancer AI Longitudinal Modeling), a transformer-based AI model, a type of neural network designed for sequential data, that uses longitudinal clinical data to provide updated risk assessments for SMM patients every three months. The model was trained on a cohort of SMM patients managed at Memorial Sloan Kettering Cancer Center (N = 408) and externally validated with a second cohort of SMM patients identified through the Danish Lymphoid Cancer Resource (DALY-CARE) database (N = 1,044). CALM addresses the architectural gap left by both static baseline models and dynamic stratification tools that update only at a few predefined time points by (i) modeling temporal trajectories rather than single time-point values, (ii) producing risk updates that are revised as new clinical data arrive, and (iii) delivering risk in three Mayo-anchored risk categories with higher accuracy than current models to better support clinical decision making.

## Methods

### Patient cohort

This retrospective study was approved by the Memorial Sloan Kettering Cancer Center (MSK) institutional review board (IRB 18-143). The SMM cohort included patients diagnosed with SMM between 2002-2019 with clinical follow-up spanning through 2023. Patient characteristics are summarized in Table 1 and have been described previously^16^. Briefly, the SMM cohort inclusion criteria required patients to have a confirmed SMM diagnosis according to the International Myeloma Working Group criteria^1^, including both radiologic evaluation showing no evidence of lytic bone disease and a bone marrow biopsy to assess the bone marrow plasma cell percentage. Because CALM needs at least two laboratory visits to produce a risk score, patients were also required to have at least two laboratory visits and at least 90 days of follow-up after SMM diagnosis. Most patients (83%) had advanced imaging at SMM diagnosis to rule out occult bone lesions (PET/CT or whole-body MRI in 67%; spine MRI or CT in 16%); the remainder had skeletal surveys. Patients were followed until MM progression or most recent follow-up. All progression events were confirmed by manual chart review. Most progression events (77%) involved CRAB end-organ damage; 16% were defined by SLiM biomarkers alone (FLC ratio or bone marrow plasma cell criteria, in similar numbers), and the remainder by a diagnosis of AL amyloidosis or other criteria. Patients had relevant laboratory testing performed regularly, which included serum protein electrophoresis (SPEP) and immunofixation, serum FLC measurements, quantitative immunoglobulins, a comprehensive metabolic panel (CMP), and a complete blood count (CBC) with differential. Missing data were imputed by carrying the last value forward. The external cohort, DALY-CARE, has been described in detail elsewhere^5^. Inclusion criteria were the same in both SMM cohorts.

**Table 1.** Cohort characteristics.

|  | **MSK** | **DALY-CARE** |
|---|---|---|
| Patients analyzed | 408 | 1,044 |
| Years of SMM diagnosis | 2002-2019 | 2011-2024 |
| Age at diagnosis, years, median (IQR) | 64.0 (55.7-72.2) | 72.4 (64.2-78.7) |
| Male sex, n (%) | 228 (55.9) | 545 (52.2) |
| **Isotype, n (%)** |  |  |
| IgG | 265 (65.0) | 631 (60.4) |
| IgA | 79 (19.4) | 291 (27.9) |
| Light chain only | 32 (7.8) | 67 (6.4) |
| Biclonal | 28 (6.9) | 36 (3.4) |
| IgM / IgD or IgE | 4 (1.0) / 0 | 14 (1.3) / 5 (0.5) |
| **At diagnosis** |  |  |
| BMPC, %, median (IQR) | 18 (13-25) | 15 (12-20) |
| BMPC >20%, n (%) | 134 (32.8) | 170 (16.3) |
| M-spike, g/dL, median (IQR) | 1.3 (0.66-1.95) | 1.00 (0.47-1.70) |
| Involved/uninvolved FLC ratio, median (IQR) | 9.7 (3.3-37.2) | 5.7 (2.3-17.2) |
| Hemoglobin, g/dL, median (IQR) | 12.8 (11.7-13.9) | 13.1 (12.2-14.2) |
| Mayo 20/2/20 low, n (%) | 144 (35.3) | 533 (51.1) |
| Mayo 20/2/20 intermediate, n (%) | 132 (32.4) | 319 (30.6) |
| Mayo 20/2/20 high, n (%) | 132 (32.4) | 192 (18.4) |
| **Follow-up** |  |  |
| Visits per patient, median (IQR) | 18 (8-28) | 17 (9-29) |
| Visits per patient-year, median (IQR) | 4.4 (3.1-6.8) | 7.4 (5.3-11.0) |
| Follow-up, years, median (reverse Kaplan-Meier) | 6.6 | 3.3 |
| Progressed to MM, n (%) | 171 (41.9) | 286 (27.4) |
| Time to progression among progressors, years, median (IQR) | 2.6 (1.3-5.0) | 1.6 (0.9-3.2) |

IQR, interquartile range; BMPC, bone marrow plasma cells; MSK, Memorial Sloan Kettering Cancer Center; DALY-CARE, Danish Lymphoid Cancer Resource.

### Model design

Briefly, CALM is a two-layer transformer-based AI model^17^ (Figure 1A-C) that was trained on longitudinal laboratory data, informed by clinical outcomes, to generate risk scores for progression from SMM to active MM. At each three-month assessment, it uses all laboratory values available up to that point, each represented four ways: its level, its change since the first measurement, its change from the patient’s peak value, and its change over the preceding three months (Figure 1B). It is trained on multiple truncated views of each patient’s history (Figure 1E) for two goals: identifying which patients will progress at all, and which will progress within the next two years (Figure 1F-G). The specifics of model design and assessment are outlined in Supplementary Methods 1. Candidate inputs were drawn from 36 routinely measured laboratory values (Supplementary Table 1), from which inputs were chosen by sequential forward selection, with the Mayo 20/2/20 variables included by design. The final inputs were six laboratory values: M-spike, involved FLC, uninvolved FLC, total protein, albumin and hemoglobin (units in Supplementary Methods 6). Each risk score was initialized using the patient’s Mayo 20/2/20 score at SMM diagnosis. Bone marrow plasma cell percentage (BMPC%) at SMM diagnosis was also included as a static input and was not updated as few patients had serial bone marrow biopsies during observation. A second model was designed in parallel to not include BMPC% at all (CALM-Blood), to allow for its application to patients who lack a current bone marrow.

**Figure 1.**
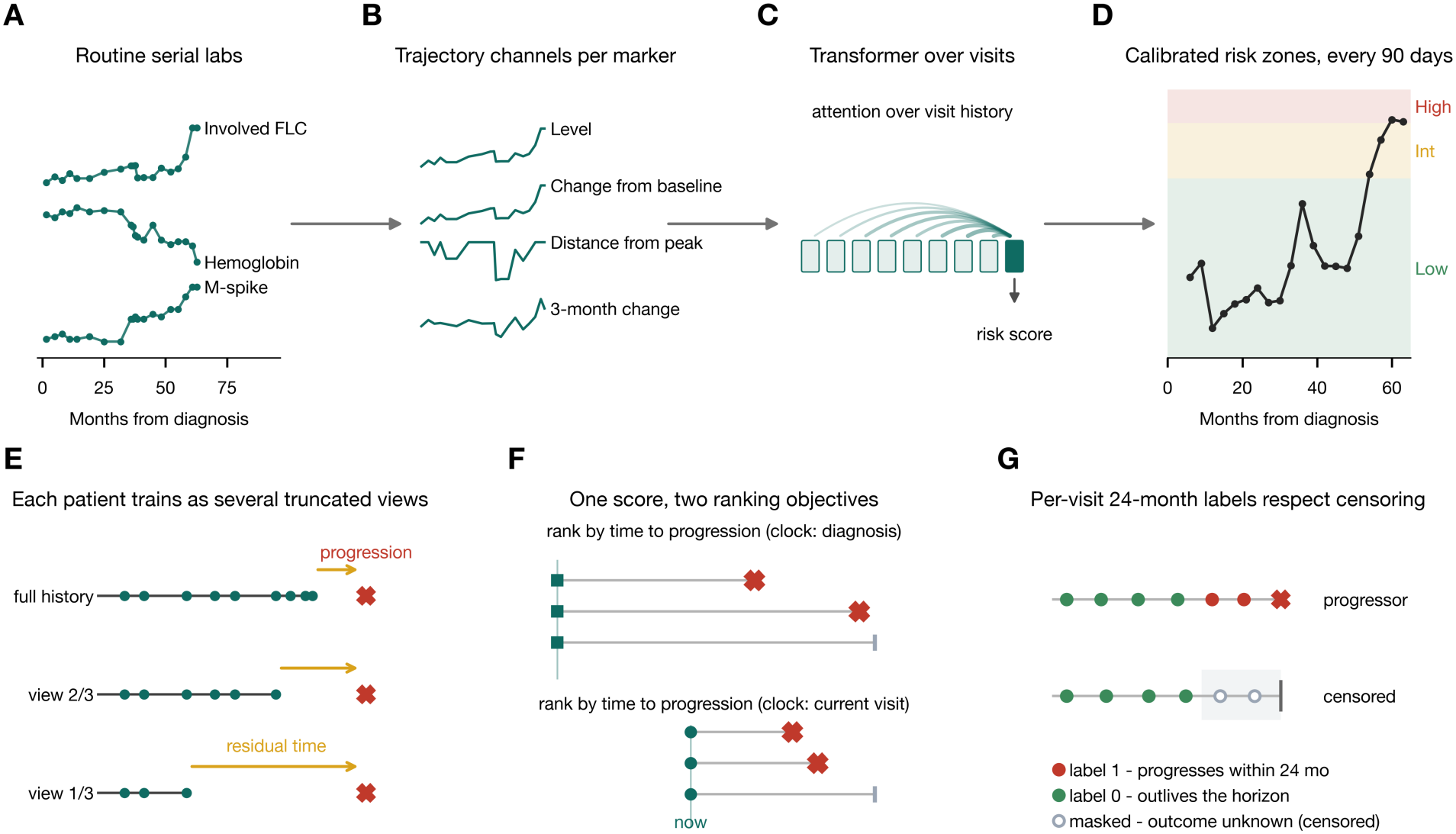
CALM reads a patient’s full laboratory history and updates their risk of progression every three months. The top row shows how CALM scores a patient; the bottom row illustrates how it is trained. (A) Serial laboratory values from routine visits for an example patient. (B) At each visit, every marker is described four ways relative to the patient’s own history: its current level, change from the first measurement, distance below its highest earlier value and change over the preceding three months. (C) A transformer, a neural network designed for sequences, relates each visit to earlier visits only and returns a risk score. (D) Every 90 days, the score is calibrated and assigned to a low-, intermediate- or high-risk zone. (E) Each patient’s record is used three times in training: cut off after one-third of their visits, after two-thirds, and in full. (F) One score is trained to rank patients by time to progression measured two ways: from diagnosis and from the current visit. (G) At every visit, the score is also trained to predict progression within 24 months.

Every 90 days, an interval selected as it matches the shortest laboratory monitoring interval recommended by the National Comprehensive Cancer Network (NCCN) for SMM^18^, the model outputs a risk score. Each risk score is then recentered against the cohort’s average score at the same time point in follow-up, to account for raw scores drifting downward with prolonged follow-up, and converted into a probability of progression within the next two years by Platt scaling. Risk scores are then assigned to low-, intermediate- or high-risk zones whose boundaries were set so that each zone’s two-year progression rate at the six-month assessment matched that of the corresponding Mayo 20/2/20 risk group (Figure 1D), with the aim that a patient in CALM’s high-risk zone at any time point has a two-year risk of progression similar to that of a newly diagnosed patient at high risk by Mayo 20/2/20. To enhance interpretability in clinical contexts, CALM displays risk scores and their changes over time on the CALM dashboard, together with each laboratory value’s contribution to each score, computed by integrated gradients^19^.

### Model evaluation

All MSK results are out-of-fold. Each patient was scored by a model trained on the other four folds of a stratified five-fold cross-validation. Because CALM updates longitudinally, we used two formulations of the concordance index (C-index), the probability that, of two patients, the one who progresses sooner receives the higher risk score. The global C-index (Harrell’s) measures how well a model ranks patients by overall risk of progression^20^; the dynamic C-index (Antolini’s) measures how well it ranks the patients still at risk at the time each progression occurs^21^. We also measured the time-dependent area under the curve (td-AUC) for progression within 24 months, and the landmark C-index (Harrell’s C-index among patients still progression-free at each landmark from 6 to 48 months). All models were compared on the same patients and assessment times, with 95% confidence intervals and paired differences from 500 patient-level bootstrap resamples. These indices were compared with those of the Mayo 20/2/20 model and PANGEA 2.0, with and without bone marrow, as described^3,15^.

As SMM patients managed in real-world settings often do not have laboratory measurements at precise three-month intervals, we re-evaluated CALM after removing visits, either at random from the middle of each patient’s history, to simulate intermittent appointment cancellation, or consecutively from the most recent visits, to simulate loss to follow-up, and measured the change in global C-index and in risk-zone agreement (Supplementary Methods 2). We then tested three reduced monitoring schedules for patients classified as low risk by CALM at the six-month landmark: quarterly for 24 months then every six months, quarterly for 24 months then annually, and quarterly for 12 months then annually (Supplementary Methods 3). We also tested whether patients whose risk returned to the low-risk zone had the same two-year progression rate as patients never assessed in the intermediate- or high-risk zone (never risk-escalated; Supplementary Methods 4).

To externally validate CALM while keeping external data from influencing model development, the locked MSK-trained model, with its calibration and risk-zone boundaries unchanged, was applied to the DALY-CARE cohort, and the same metrics were computed and compared with those of Mayo 20/2/20 and PANGEA 2.0. To test whether differences between the cohorts limited performance, CALM was also trained from scratch on DALY-CARE data and, separately, the MSK model was fine-tuned on DALY-CARE data. Both were evaluated out of fold within DALY-CARE (Supplementary Methods 5).

#### Code availability

Both the code and model weights for CALM will be available for research use at github.com/aksimhal/CALM.

## Results

### Study cohorts

The MSK SMM cohort included 408 eligible patients (56% male, median age 64 years, Table 1). At baseline, 35% were low risk, 32% were intermediate risk, and 32% were high risk, as defined by Mayo 20/2/20. The median follow-up was 6.6 years, and 42% of patients progressed to MM, at a median of 2.6 years after the initial SMM diagnosis. Thirty patients (7%) died without progressing to active MM. Patients had a median of 18 visits with laboratory values tested, and a median of 4.4 visits per patient-year throughout the observation period. The DALY-CARE cohort comprised 1,044 patients from a previously described nationwide, registry-based SMM cohort^5^, rather than a single center. In contrast to the MSK SMM cohort, the DALY-CARE cohort was older and was enriched with SMM patients at lower risk of progression to active MM. Specifically, 51% of patients were low risk by Mayo 20/2/20, and the median age at diagnosis was 72 years. The median follow-up was 3.3 years, and 27% of patients progressed to MM, at a median of 1.6 years after the initial SMM diagnosis. The varied nature of these datasets provides an appropriate evaluation framework for CALM.

### CALM outperformed existing models in the development cohort

In the MSK cohort, CALM had higher global and dynamic C-indices than Mayo 20/2/20 and PANGEA 2.0 with bone marrow input (Figure 2A), with a global C-index of 0.828 (95% CI 0.799-0.859) and a dynamic C-index of 0.827 (0.790-0.860). Without bone marrow input, CALM-Blood (global C-index 0.810, dynamic C-index 0.805) also scored higher than PANGEA 2.0 without bone marrow input. For predicting progression within 24 months, CALM’s time-dependent AUC was higher than both comparators at every landmark from 6 to 48 months, averaging 0.81 (95% CI 0.77-0.85) **(Figure 2B)**.

**Figure 2.**
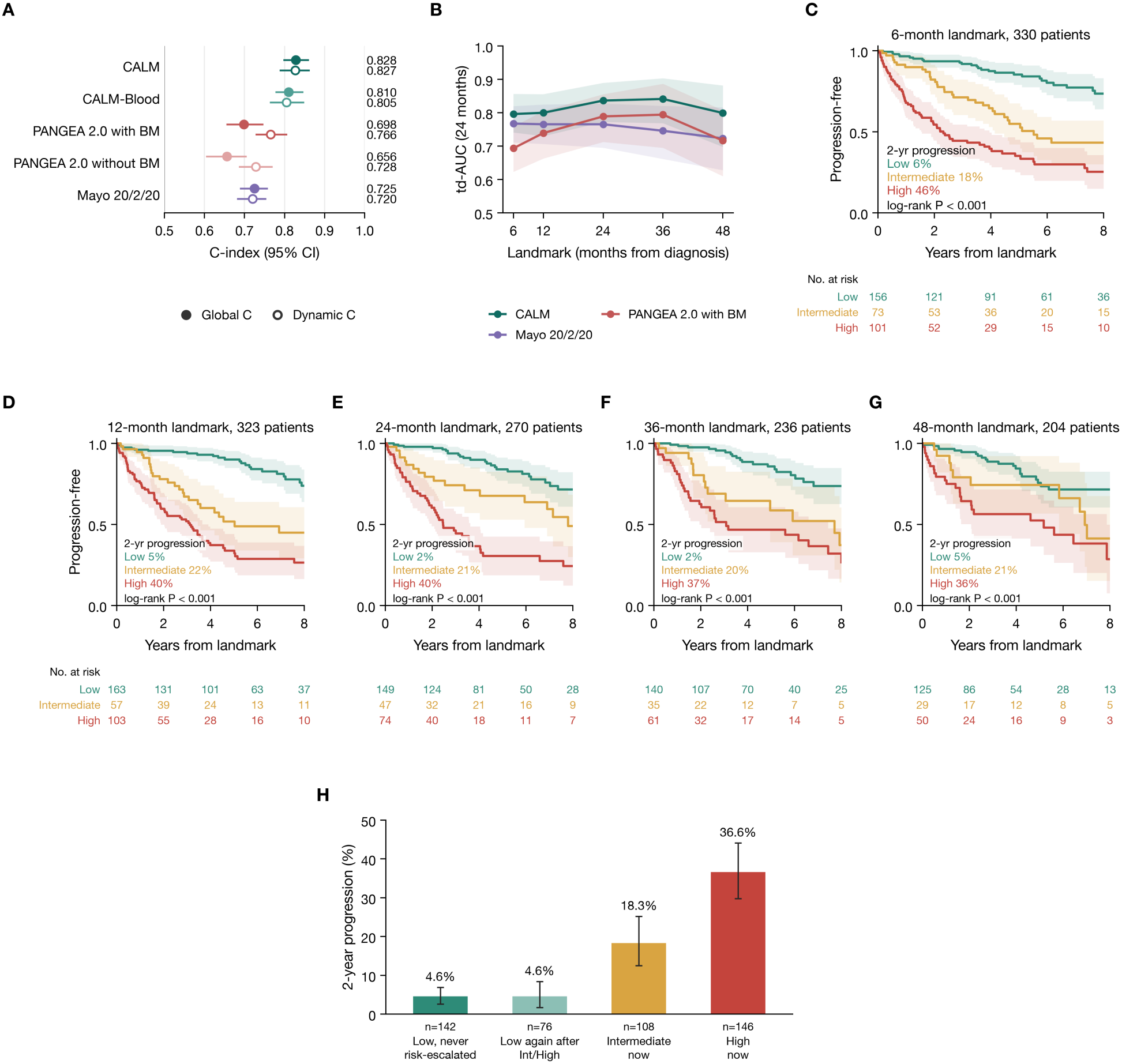
CALM discriminates progression better than existing models, and its risk zones separate patients at every landmark. (A) Global C-index (filled circles) and dynamic C-index (open circles), with 95% confidence intervals for CALM, CALM-Blood, PANGEA 2.0 with and without bone marrow (BM) input, and Mayo 20/2/20. (B) Time-dependent area under the curve (td-AUC) at landmarks 6 to 48 months after diagnosis. Shading shows 95% confidence intervals. (C) Progression-free survival from the six-month landmark by CALM risk zone, in the 330 patients who could be scored then (of the 408, 6 progressed and 9 were censored before six months, and 63 had fewer than the two laboratory visits CALM needs to produce a score). (D-G) As in C, from the 12-, 24-, 36- and 48-month landmarks (323, 270, 236 and 204 patients), with each patient’s zone taken from their score at that landmark and the boundaries from C left unchanged. Pairwise log-rank P values between zones at each landmark are given in Supplementary Table 2. (H) Two-year progression (95% CI) at yearly landmarks from 12 to 84 months, by CALM zone at the landmark: low and never risk-escalated, low again after an intermediate- or high-risk assessment, intermediate, and high. Assessments are pooled across landmarks; n is the number of patients in each group.

Several of CALM’s inputs reflect alternative measurements of serum paraprotein levels. Most notably, the M-spike represents a component of serum total protein; total protein was chosen by forward selection, and the M-spike was included by design as a Mayo 20/2/20 variable. To test whether any of the six inputs were redundant, we measured their correlation across all laboratory assessments in the MSK cohort. M-spike and total protein were the most strongly correlated pair across assessments (Spearman ρ = 0.76), but their changes over time within patients correlated only moderately (ρ = 0.40). Correlations among the other inputs were weaker (Supplementary Figure 1). This indicates that although these laboratory values often report on plasma cell burden in different ways, they are not purely redundant measurements and together yield a strong predictive model.

In addition to a calibrated risk score, CALM assigns each assessment to a low-, intermediate- or high-risk zone. The zone boundaries were anchored to the Mayo 20/2/20 two-year progression rates at the six-month assessment, and the zones kept their order and similar rates at every later landmark (Figure 2C-G). From 6 to 48 months, two-year progression was 36-46% in the high-risk zone, 18-22% in the intermediate-risk zone, and 2-6% in the low-risk zone. Patients whose risk returned to the low-risk zone after an intermediate- or high-risk assessment had the same two-year progression rate as patients who remained low risk and were never risk-escalated by CALM (4.6% [95% CI 1.7-8.4] vs 4.6% [2.6-6.9]; Figure 2H).

CALM’s output is also displayed in an interactive dashboard that shows, for each patient every three months, a risk score mapped to the three risk zones, alongside the trajectories of the six input laboratory values and a heat map of how each value contributed to each assessment. Two example patients illustrate how CALM displays risk changes over time. In the first (Figure 3A-B), a patient at intermediate risk by Mayo 20/2/20 was assessed by CALM as low risk for the first five years of monitoring. The risk then rose to the intermediate- and then high-risk zone before progression to active MM at month 97, driven mainly by rising total protein, FLC ratio and involved FLC and by falling hemoglobin and albumin. In the second (Figure 3C-D), a patient at high risk by Mayo 20/2/20 was briefly in CALM’s high-risk zone at month 9, when involved FLC spiked. As serum markers stabilized, the patient moved to the low-risk zone and largely remained there over 6.6 years of follow-up without progression.

**Figure 3.**
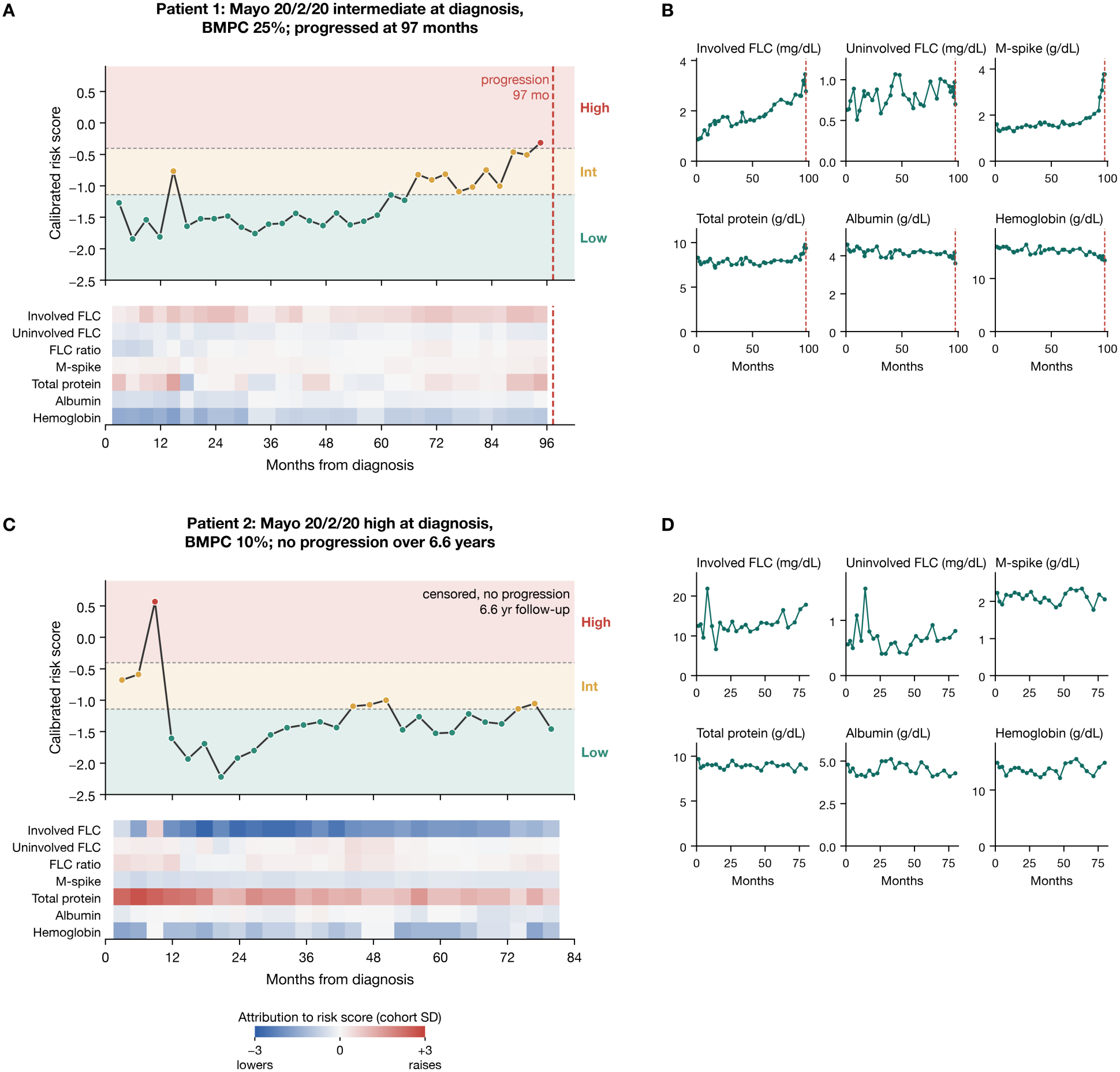
CALM reassesses risk every three months, and a patient’s risk can escalate or de-escalate at every evaluation interval. (A) Patient 1: Mayo 20/2/20 intermediate risk at diagnosis, bone marrow plasma cells (BMPC) 25%; progressed to MM at 97 months. Top: CALM risk score at each three-month assessment. Shaded bands show the risk zone, and the dashed red line marks progression. Bottom: how much each laboratory input raised (red) or lowered (blue) each score. Each cell is the integrated-gradients attribution of that input to that score, divided by the standard deviation of all attributions across the cohort (408 patients, 7,621 assessments), so 0 means no effect; the color scale below panel C runs from −3 to +3. (B) Patient 1’s six laboratory input values over follow-up. (C, D) Same as (A) and (B) for patient 2: Mayo 20/2/20 high risk at diagnosis, BMPC 10%; followed for 6.6 years without progression.

### CALM tolerates missed visits and supports reduced monitoring of low-risk patients

We next assessed CALM when laboratory visits were removed to simulate the inconsistent follow-up often seen in real-world practice settings **(Figure 4A)**. Removing up to three random visits from the middle of a patient’s history left the global C-index essentially unchanged (0.820 vs 0.822 with all visits). With more missed visits it declined gradually, to 0.780 with 10 removed (**Figure 4B)**. Removing the most recent visits, to simulate loss to follow-up, had a larger effect, with the C-index falling to 0.761 after 10 were removed. Risk-zone assignments changed for 5-13% of patients when random visits were removed and for 16-28% when the most recent visits were removed, increasing with the number of missed visits **(Figure 4C)**.

**Figure 4.**
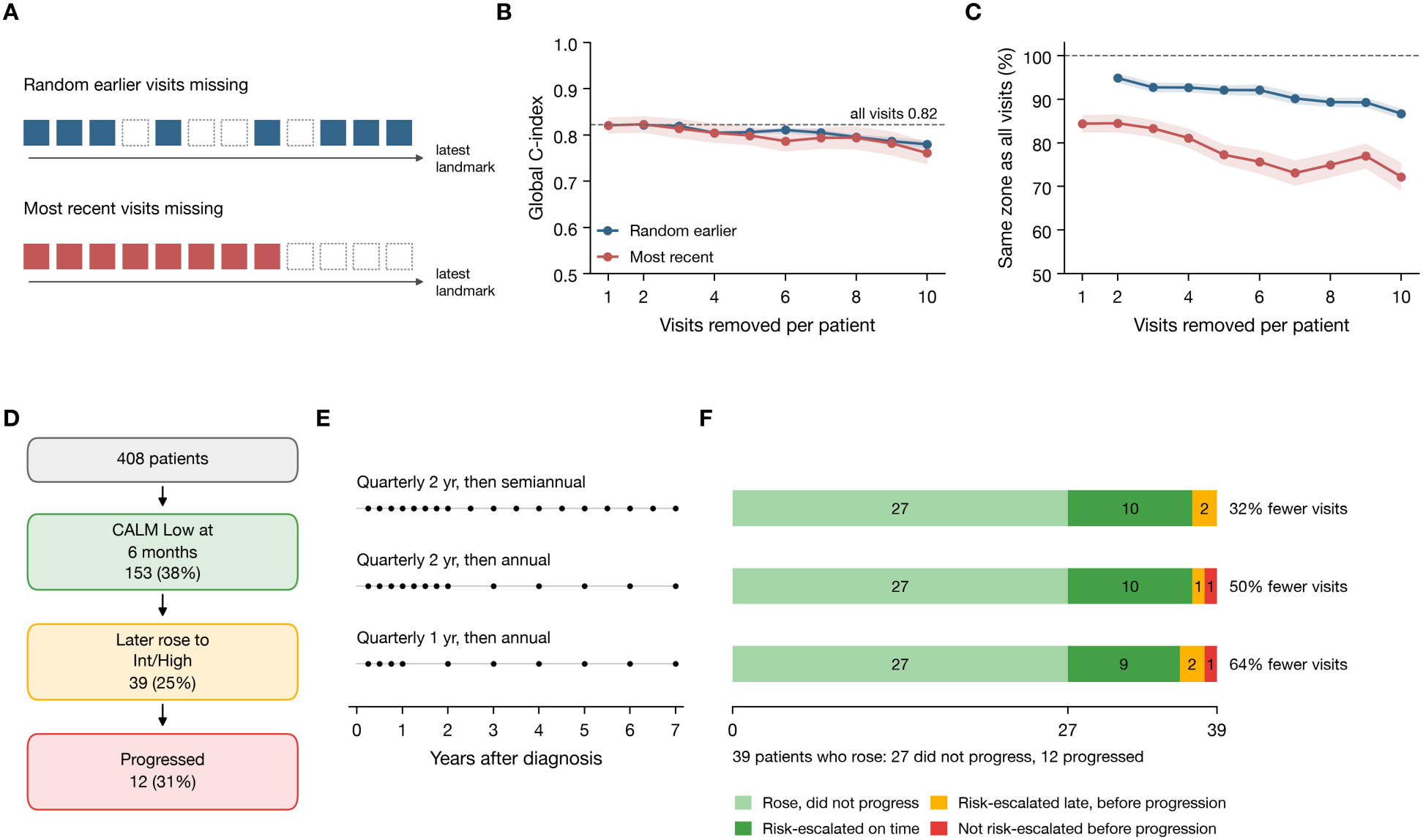
CALM’s risk assessments hold up when visits are missed, and patients who are low risk at six months can be assessed less often. (A) Two ways of removing visits at each patient’s latest assessable landmark: random earlier visits (blue; the first and most recent visits are kept) or the most recent visits (red). Dotted squares mark removed visits. (B) Global C-index after removing 1 to 10 visits per patient (2 to 10 for random earlier visits); the dashed line is the C-index with all visits in the 348 patients with an assessable landmark. (C) Percentage of patients assigned the same risk zone as with all visits. (D) Patients in the CALM low-risk zone at the six-month landmark, those who later rose to intermediate or high risk under quarterly assessment, and those who progressed. (E) Three relaxed assessment schedules, from most to fewest assessments; dots mark scheduled assessments. (F) Outcome under each schedule (rows match E) for the 39 patients who rose: did not progress; progressed and risk-escalated at the same assessment as under quarterly monitoring (on time); risk-escalated later but before progression; or not risk-escalated before progression. Percentages at right give the reduction in visits relative to quarterly monitoring across all 153 low-risk patients.

We then tested three reduced monitoring schedules in the 153 patients classified as low risk by CALM at the six-month landmark. Under strict quarterly assessment, 39 of them later rose to intermediate or high risk, 12 of whom progressed to active MM **(Figure 4D)**; of the 114 who stayed low, 16 progressed. With quarterly visits for two years followed by semiannual visits, 10 of the 12 progressors were risk-escalated at the same time as under strict quarterly monitoring, and two were risk-escalated later but before progression to active MM. With annual visits after two years of quarterly monitoring, 10 were risk-escalated on time, one late and one not before progression. With annual visits after one year, the counts were nine, two and one **(Figure 4E-F)**. The semiannual schedule required 32% fewer visits across all 153 low-risk patients **(Figure 4F)**.

### External validation

To externally validate CALM, the locked model and its risk-zone boundaries were applied to the 1,044 patients in the DALY-CARE cohort. Compared with the MSK cohort, DALY-CARE patients were older, more often had low-risk SMM at diagnosis, had shorter follow-up and were evaluated more frequently. Despite these differences, CALM’s global C-index was 0.803, compared with 0.716 for Mayo 20/2/20 and 0.710 for PANGEA 2.0 with bone marrow input (Figure 5A). At landmarks from 6 to 48 months, CALM’s landmark C-index was similar to that of PANGEA 2.0 and higher than that of Mayo 20/2/20 (Figure 5B).

**Figure 5.**
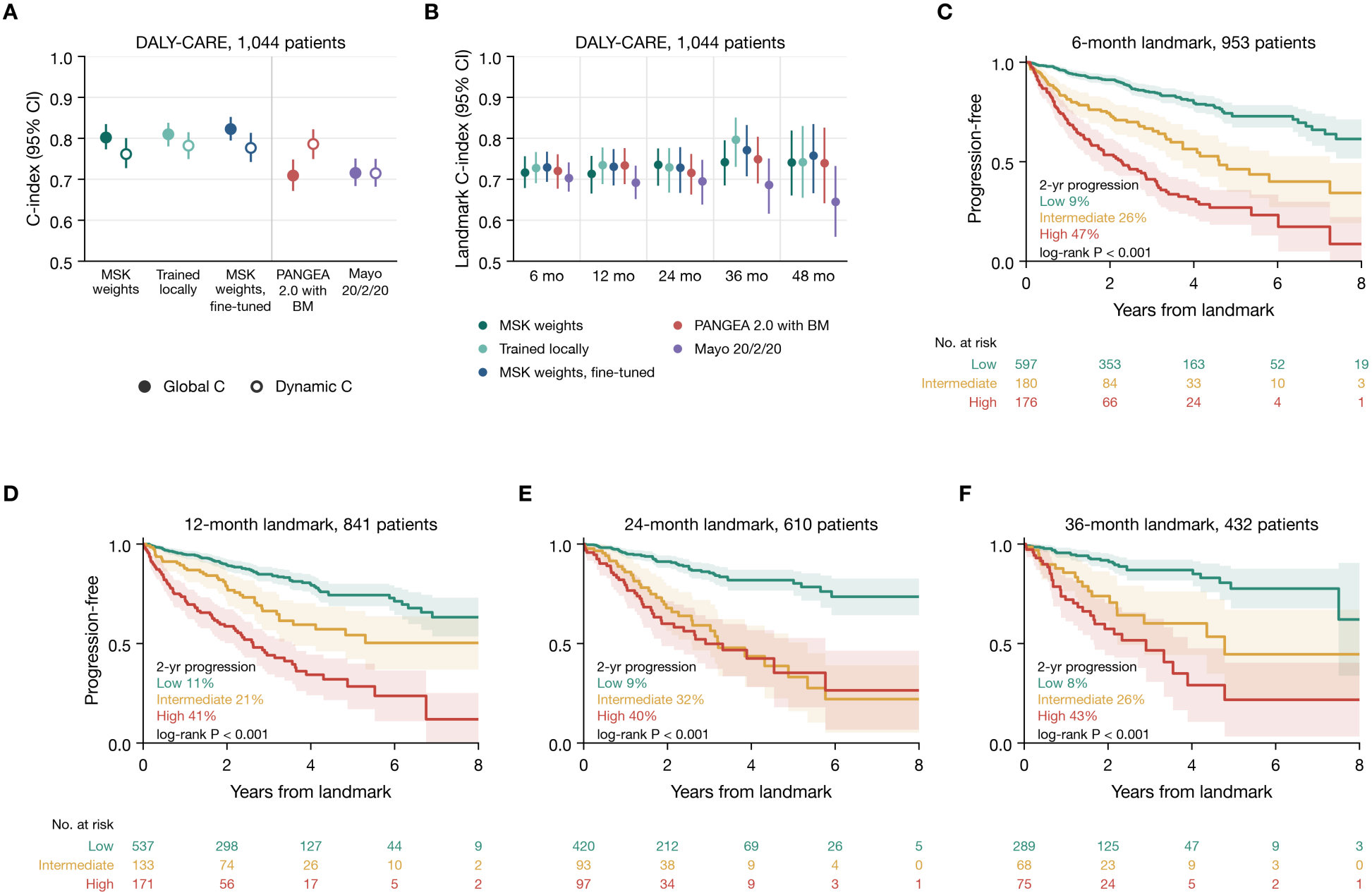
CALM transfers to an external nationwide cohort without retraining. (A) Global C-index (filled circles) and dynamic C-index (open circles), with 95% confidence intervals, at DALY-CARE (1,044 patients) for three versions of CALM and two comparators. The CALM versions are the MSK model applied unchanged (MSK weights), a model trained on DALY-CARE (trained locally) and the MSK model fine-tuned on DALY-CARE; the comparators are PANGEA 2.0 with bone marrow (BM) input and Mayo 20/2/20. All models were scored on the same patients, and the locally trained and fine-tuned models out of fold. (B) Landmark C-index with 95% confidence intervals at landmarks 6 to 48 months after diagnosis for the same models. (C-F) Progression-free survival by CALM risk zone from the 6-, 12-, 24- and 36-month landmarks (953, 841, 610 and 432 patients), scored by the locked MSK model with the MSK zone boundaries, without recalibration.

To test whether the lower performance than at MSK reflected the model or the cohort, we retrained CALM on DALY-CARE data. The retrained model’s global C-index (0.810) was similar to that of the locked model, and fine-tuning the MSK model on DALY-CARE data gave the highest, 0.823. CALM’s dynamic C-index did not differ significantly from that of PANGEA 2.0 with bone marrow input (0.787) after either retraining (0.783) or fine-tuning (0.777) on DALY-CARE data, which scored slightly higher than the MSK model applied unchanged (0.762; Figure 5A).

With zone boundaries fixed at the six-month landmark, CALM’s risk zones kept their order at every later landmark in DALY-CARE (Figure 5C-F). At the six-month landmark, two-year progression in the high-risk zone matched MSK (47% vs 46%), while the low- and intermediate-risk zones ran higher (9% vs 6% and 26% vs 18%).

## Discussion

Management of SMM remains challenging because most existing risk models do not use longitudinal data to accurately predict the risk of progression from SMM to MM. Traditional models, like Mayo 20/2/20, discriminate well at diagnosis but are static. They assign a low-, intermediate- or high-risk label at diagnosis that is never adjusted as disease evolves, and they cannot de-escalate a patient whose disease markers remain stable. Newer dynamic models, like PANGEA 2.0, do incorporate time-dependent covariates, but still reduce all serial laboratory values to a few prespecified change thresholds, some of which require up to two years of continuous follow-up before risk can be reassessed. We therefore developed CALM, a transformer-based model that updates risk every three months as new laboratory data arrive. CALM uses standard laboratory data together with BMPC%, and CALM-Blood can be applied without bone marrow data, extending its use to practice settings where invasive bone marrow biopsies are not routinely performed during surveillance. CALM’s output is mapped to risk zones anchored to Mayo 20/2/20 progression rates, the thresholds commonly used to define high-risk SMM, to facilitate adoption in clinical practice.

Clinician interpretability was a critical priority when designing CALM. We developed the CALM dashboard, which displays each patient’s risk trajectory and which laboratory values, at which visits, contributed to each risk assessment. The transparency of these explainable AI features may help build clinician trust in an otherwise “black box” model. Presenting each patient’s risk as a dynamic curve simplifies the interpretation of changes in risk over time and of the markers driving them. Importantly, the model can de-escalate patients whose serum markers remain stable, regardless of their baseline risk. Patients who were de-escalated in this way had the same two-year progression rate as those who remained low risk and were never risk-escalated. CALM’s inputs include several measures of monoclonal protein (involved FLC, M-spike and total protein), but their changes over time correlated only moderately, suggesting that each carries information the others do not.

CALM was trained jointly to identify which patients will progress at all and which will progress within two years. The model discriminated well, with global and dynamic C-indices (0.828 and 0.827) that exceeded those of Mayo 20/2/20 and PANGEA 2.0 with bone marrow input. The CALM cohort was smaller than PANGEA’s training cohort but had more follow-up laboratory visits per patient (18 vs. 4) and longer follow-up (6.6 vs. 3.7 years)^15^. CALM was also validated on a large external cohort of more than 1,000 patients without retraining or recalibration. Its global C-index of 0.803 was higher than those of Mayo 20/2/20 and PANGEA 2.0, even though the Danish DALY-CARE cohort, a population-based, real-world registry cohort, differed substantially from the training cohort in baseline disease characteristics. Retraining CALM on DALY-CARE data yielded performance similar to the locked MSK model, and fine-tuning the MSK model on DALY-CARE data gave the highest global C-index (0.823).

Over recent years, several trials have reported clinical benefits of early treatment for high-risk SMM. These include the AQUILA trial of single agent daratumumab for HR SMM, which showed prolonged time to progression compared with observation alone, a treatment approach that was later FDA approved^7^. Several single arm studies of systemic therapy for SMM have also been performed. The GEM-CESAR and ASCENT trials used three- or four-drug regimens similar to current MM induction therapy, and both showed high response rates in SMM^22,23^. Moreover, B-cell maturation antigen (BCMA) bispecific antibodies for high-risk SMM showed high response rates as single agent treatment or in combination with anti-CD38 monoclonal antibodies^24–27^. CAR T cell therapy, on the other hand, demonstrated high response rates but with notable toxicities, including infection risk and persistent neurotoxicity^8^. Definitions of HR SMM varied significantly between these trials. Combined with the unclear survival benefit of early systemic therapy and the notable risk of treatment-related toxicity in SMM patients, who are by definition asymptomatic, this indicates an unmet clinical need to identify not only which SMM patients are truly at highest risk of progression, but also when that progression becomes imminent. The cost of misclassifying patients with stable disease markers as high risk becomes more apparent, as patients who are not appropriately reclassified as lower risk may be shunted towards treatment regimens that carry significant side effects. CALM, by revising risk in both directions, may therefore help identify the right patients, at the right time, for intervention, either with standard-of-care systemic therapy or through enrollment in prospective clinical trials.

Another strength of CALM is that it tolerates the irregular visit schedules of real-world practice. In simulations, the global C-index was essentially unchanged with up to three missed visits and declined gradually with more, with a larger effect when the most recent visits were missing, reflecting a patient lost to follow-up. Given this minimal deterioration in predictive power with missed visits, we also simulated relaxed surveillance for low-risk patients. With semiannual assessment after two years of quarterly visits, all 12 low-risk patients who rose in risk and later progressed were still risk-escalated before progression to active MM, and total visits fell by 32%. Risk-adapted surveillance may therefore be feasible for some low-risk patients, sparing them frequent monitoring and reducing healthcare utilization in a patient population that may not need it.

This study has several limitations. First, all data were analyzed retrospectively. The training cohort came from a tertiary referral center with a higher rate of progression to active MM than is typical for SMM, as the lower-risk DALY-CARE population illustrates. Additionally, CALM does not use cytogenetic data, which may further refine risk estimates. CALM also relies on laboratory values alone, so progressions detected on imaging without preceding laboratory changes, such as new bone lesions or plasmacytomas, are inherently harder to anticipate. Finally, the missed-visit and relaxed-surveillance analyses were simulations based on retrospective data and may not capture how patients behave on a modified surveillance schedule.

Overall, our findings suggest that dynamic risk scores in SMM can be further improved by using the wealth of longitudinal data collected in routine clinical care. Models like CALM that represent these data through continuously updating risk trajectories may provide a more accurate reflection of a patient’s true risk of progression to MM. As trials of early treatment in SMM expand, the central challenge is identifying the patients who will clearly benefit from early intervention.

## Funding acknowledgements

This work was supported by the National Institutes of Health/National Cancer Institute Memorial Sloan Kettering Cancer Center Support Grant (P30 CA008748), the HealthTree Foundation (AKS), and the Breast Cancer Research Foundation (MATH-23-001, AKS & JOD). RSF is supported by the American Society of Hematology. MW is supported by the Danish Data Science Academy, which is funded by the Novo Nordisk Foundation (NNF21SA0069429) and Villum Fonden (40516). FM is supported by NIH-NCI (R37CA289752), Myeloma Solution Funds, Comedy vs Cancer, Cycle for Survival, and the Paula and Rodger Riney Foundation.

