## Supplement for "Predicting progression in smoldering multiple myeloma: a dynamic AI model that updates risk at every clinical visit"

### Supplementary Information

#### Supplementary Methods

##### *Supplementary Methods 1. Model design*

CALM is a transformer encoder with two layers, two attention heads and a 64-dimensional embedding. A causal attention mask ensures that the risk score at each assessment uses only data available up to that time, and positions are encoded by time since diagnosis. Each of the six laboratory values, and the involved-to-uninvolved free light chain (FLC) ratio derived from them, is represented four ways: its log-transformed level, its change since the first measurement, its change from the patient’s peak, and its change over the most recent interval of at least three months. An M-spike-present flag distinguishes light-chain-only SMM. Bone marrow plasma cell percentage (BMPC%) at SMM diagnosis enters as a static input, and the patient’s Mayo 20/2/20 risk group at SMM diagnosis initializes the risk score.

Training uses multiple truncated views of each patient’s history, so that early assessments are learned as well as late ones, with a loss that combines ranking patients by time to progression with predicting progression within two years. Models were trained and evaluated by stratified five-fold cross-validation. The full architecture and training parameters are in the code repository.

##### *Supplementary Methods 2. Missed-visit analysis*

To test how missing visits affect CALM in the MSK cohort, visits were removed from each patient’s laboratory history in two ways. First, $k$ visits ($k$ = 2-10) were removed at random from the middle of each history, always keeping the first and the most recent visit. This was repeated 20 times per patient, and results are reported as the mean and standard deviation across draws. Second, the $k$ most recent visits ($k$ = 1-10) were removed to simulate loss to follow-up, with standard deviations from 200 bootstrap resamples of patients.

Each patient was scored at their latest landmark (6, 12, 24, 36 or 48 months after diagnosis) at which they were still progression-free and had at least three visits, and the global C-index was computed at that landmark. Risk-zone agreement is the proportion of patients assigned the same risk zone with and without the removed visits. Patients with too few visits for a given $k$ were excluded at that $k$, so the number of patients evaluated falls from 348 ($k = 1$) to 210 ($k = 10$).

##### *Supplementary Methods 3. Reduced monitoring of low-risk patients*

Patients in the low-risk zone at the six-month assessment who were still progression-free were re-scored under each reduced schedule: quarterly for 24 months, then every six months; quarterly for 24 months, then annually; and quarterly for 12 months, then annually. At each scheduled assessment, laboratory visits within 45 days of the scheduled month were kept and all others removed, and the assessment was scored out of fold from the kept visits on or before that month, provided at least two were available.

For patients whose risk rose to the intermediate- or high-risk zone under quarterly assessment, a reduced schedule was on time if it risk-escalated the patient within 45 days of the quarterly escalation, late if it did so later but before progression or censoring, and missed the patient if it never did so before progression or censoring. Visits saved is one minus the ratio of scheduled to quarterly assessments over each patient’s follow-up.

##### ***Supplementary Methods 4. Return-to-low analysis***

At yearly checkpoints from one to seven years after diagnosis, every patient who had not yet progressed was grouped by their CALM risk zone at that checkpoint and at all earlier assessments. The four groups were: low risk and never previously intermediate or high risk; low risk after an earlier intermediate- or high-risk assessment; currently intermediate risk; and currently high risk. Two-year progression from each checkpoint was estimated by Kaplan-Meier, pooling checkpoints, with 95% confidence intervals from 500 bootstrap resamples of patients.

##### ***Supplementary Methods 5. External validation***

The locked MSK model was applied to the DALY-CARE cohort with its weights, calibration and risk-zone boundaries unchanged. For the retrained model, CALM was trained from scratch on DALY-CARE data, and each patient was scored by the model whose training folds excluded that patient. For the fine-tuned model, training started from the MSK weights at one-tenth of the original learning rate and was evaluated out of fold in the same way. For both models, the calibration and risk-zone boundaries were re-derived from the out-of-fold DALY-CARE scores.

##### ***Supplementary Methods 6. Laboratory units***

CALM’s inputs are expected in US conventional units: involved and uninvolved FLC in mg/dL; M-spike, total protein, albumin and hemoglobin in g/dL; and BMPC% in percent.

### Supplementary Figures

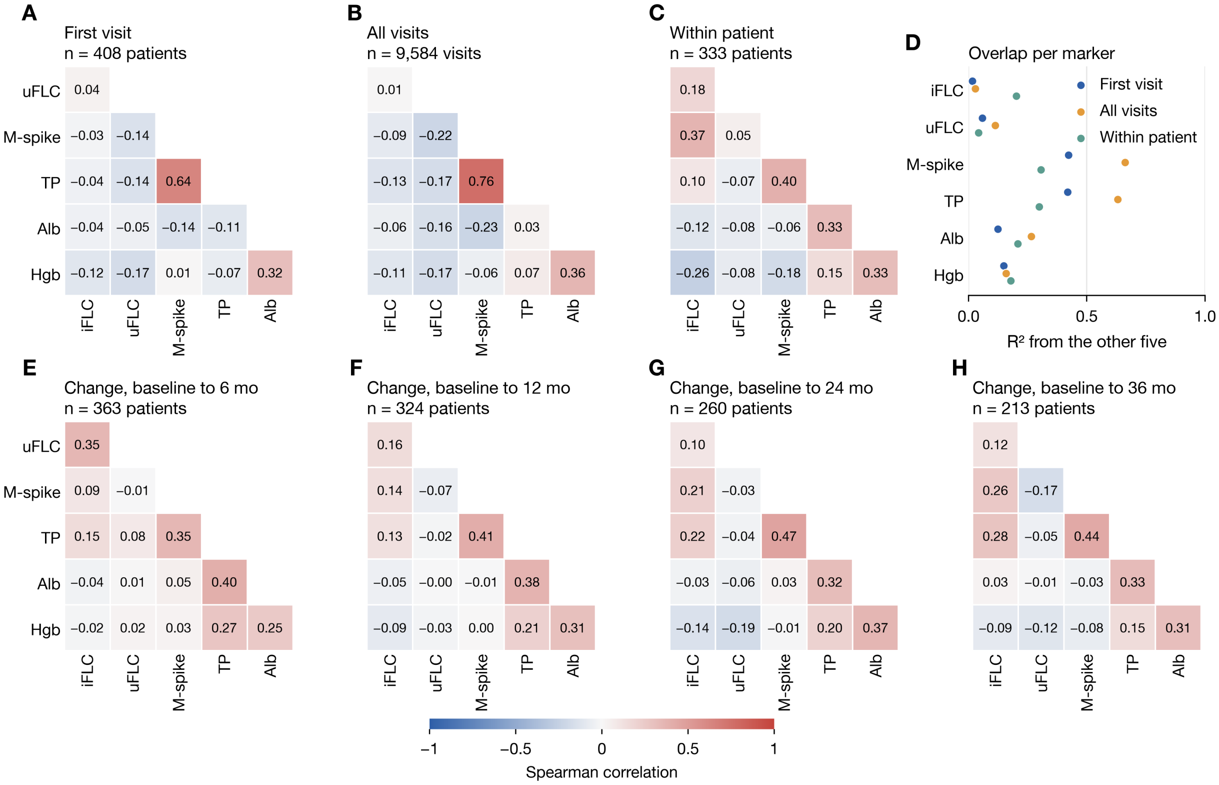


**Supplementary Figure 1. Correlation among CALM’s six laboratory inputs in the MSK cohort (408 patients).** (A) First visit. (B) All pre-progression visits. (C) Within patient: each patient’s six-month window medians minus their own average. (D) Overlap per input: the share of each input’s variation that the other five explain together (rank-based $R^2$), for the views in A-C. (E-H) Change from the first visit to 6, 12, 24 and 36 months, as absolute differences. Cells show Spearman correlations of measured values. iFLC and uFLC, involved and uninvolved free light chain; TP, total protein; Alb, albumin; Hgb, hemoglobin.

### Supplementary Tables

**Supplementary Table 1. Candidate laboratory values.** The 36 routinely measured laboratory values from which CALM’s inputs were selected. The six final inputs are marked with an asterisk. CALM also uses the involved-to-uninvolved FLC ratio, which is computed from two of its inputs.

| Panel | Laboratory values |
| --- | --- |
| Complete blood count with differential (19) | Hemoglobin*, hematocrit, red blood cell count, mean corpuscular volume, mean corpuscular hemoglobin, mean corpuscular hemoglobin concentration, red cell distribution width, white blood cell count, platelets, neutrophils (% and absolute), lymphocytes (% and absolute), monocytes (% and absolute), eosinophils (% and absolute), basophils (% and absolute) |
| Chemistry (8) | Total protein*, albumin*, calcium, creatinine, sodium, potassium, glucose, lactate dehydrogenase |
| Serum protein electrophoresis (3) | M-spike (sum of all M-spikes)*, largest single M-spike, gamma globulin |
| Serum free light chains (3) | Involved FLC*, uninvolved FLC*, kappa/lambda FLC ratio |
| Quantitative immunoglobulins (3) | IgG, IgA, IgM |

FLC, free light chain.

**Supplementary Table 2. Pairwise comparisons of CALM risk zones in the MSK cohort.** Two-year progression from each landmark by Kaplan-Meier, and unadjusted two-sided log-rank P for each pair of zones (Figure 2C-G).

| Landmark | Patients at risk (low / int / high) | Two-year progression, % (low / int / high) | P, low vs int | P, int vs high | P, low vs high |
| --- | --- | --- | --- | --- | --- |
| 6 months | 156 / 73 / 101 | 6.4 / 17.7 / 45.6 | <0.001 | <0.001 | <0.001 |
| 12 months | 163 / 57 / 103 | 4.5 / 22.1 / 40.4 | <0.001 | 0.001 | <0.001 |
| 24 months | 149 / 47 / 74 | 2.1 / 20.5 / 39.7 | <0.001 | 0.009 | <0.001 |
| 36 months | 140 / 35 / 61 | 2.4 / 19.6 / 37.4 | <0.001 | 0.08 | <0.001 |
| 48 months | 125 / 29 / 50 | 5.3 / 20.9 / 35.5 | 0.04 | 0.20 | <0.001 |

int, intermediate.
